# Multivariate Genome-wide Modeling Reveals Widespread Pleiotropy Linking Circulating Metabolites to Human Diseases

**DOI:** 10.64898/2026.12.15.26370516

**Authors:** Leticia M. Spindola, Jun He, Dan Qiu, Gunnar Mellgren, Simon N. Dankel, Johan Fernø, Stephanie Le Hellard, Valeriya Lyssenko, Renato Polimanti

**Affiliations:** Department of Clinical Science, Center for Diabetes Research, University of Bergen, Bergen, Norway; Department of Psychiatry, Yale University School of Medicine, New Haven, CT, USA; Estonian Genome Centre, Institute of Genomics, University of Tartu, Tartu, Estonia; Department of Preventive Medicine, School of Public Health, Anhui University of Science and Technology, Hefei, Anhui, China; Hormone Laboratory, Department of Medical Biochemistry and Pharmacology, Haukeland University Hospital, Bergen, Norway; Mohn Research Center for Diabetes Precision Medicine, Department of Clinical Science, University of Bergen, Bergen, Norway; Department of Clinical Science, University of Bergen, Bergen, Norway; Dr. Einar Martens Research Group for Biological Psychiatry, Center for Medical Genetics and Molecular Medicine, Haukeland University Hospital, Bergen, Norway

## Abstract

Metabolite-disease associations may reflect metabolite-specific effects or pleiotropy across related metabolites. To distinguish them, we derived 58 polygenic scores (PGSes) from 222 metabolites, representing 13 metabolome domains. Testing 639 outcomes in UK Biobank (UKB, N=361,855), we identified 4,328 PGS-disease associations (false discovery rate q<0.05). When genetically correlated PGSes were modelled jointly, we distinguished metabolite-specific effects from those influenced by metabolome pleiotropy, identifying associations whose effect size increased and those whose effect direction changed relative to univariable models (2% and 13%, respectively). In All of Us Research Program (AoU, N=99,538), replication rates varied across phecode categories (e.g., endocrine/metabolic 60%, circulatory system 41%, and digestive 5%). The glycoprotein acetyls PGS was associated with all 17 phecode categories in UKB, but was enriched for circulatory and endocrine/metabolic outcomes, whose associations remained significant in multivariable models in both UKB and AoU. These findings highlight the widespread genetic pleiotropy linking circulating metabolites to human diseases.

## 1. INTRODUCTION

Circulating metabolites are markers of metabolic processes essential for human health, capturing biological dynamics related to several pathways such as lipid, glucose, and amino acid metabolism, as well as inflammation and fatty acid composition^1^. Due to their relationship with pathways affected by disease pathogenesis, they may inform the interplay among biology, environment, and human health^2^. Therefore, understanding the biological dynamics linking circulating metabolites to clinical outcomes may open new directions for identifying peripheral biomarkers to monitor disease risk and individual trajectories.

Studies based on the high-throughput measurement of hundreds of circulating metabolites have been widely used to identify metabolic signatures associated with traits and clinical outcomes^3^. However, disentangling the extent to which metabolite–disease associations reflect genetic liability, environmental exposures, and disease processes remains a major challenge^4^. Multiple investigations have characterized the genetic variation contributing to inter-individual variation of circulating metabolites^5–10^. By leveraging these data, we can assess biomarkers of disease risk that are less directly influenced by environmental variation or disease state.

Many studies have shown that circulating metabolites are highly pleiotropic (i.e., the influence of genetic variants on multiple traits)^10,11^, and pleiotropy can act both among metabolites (within-metabolome pleiotropy)^9,10,12^ and between metabolites and clinical outcomes (metabolome–phenome pleiotropy)^11–15^. Despite these advances, the genetic pleiotropy linking circulating metabolites to diverse clinical categories remains incompletely understood^12–14^. A challenge in investigating metabolome–phenome pleiotropy is that metabolites within the same domain share genetic determinants, so analysing then one at a time can mask effects acting across multiple metabolites or related health outcomes. In this context, modelling the correlation structure among metabolites could resolve pleiotropic mechanisms that pairwise metabolite–outcome analyses cannot capture.

In the present study, we aimed to distinguish metabolite-specific effects from those reflecting pleiotropy across related metabolites, applying multivariate approaches to comprehensively assess the pleiotropy linking the circulating metabolome with the clinical phenome (Figure 1). Specifically, we leveraged genome-wide data informative of 222 circulating metabolites assessed in 136,016 participants^10^ to characterize within-metabolome pleiotropy using hierarchical clustering and genomic structural equation modeling (gSEM)^16^. We then constructed polygenic scores (PGSes) capturing this pleiotropy and tested them for association with 639 phenotypes derived from electronic health records (EHR; i.e., phecodes) available from 361,855 participants of European descent enrolled in the UK Biobank (UKB)^17^. To assess the generalizability of PGS associations observed in UKB, we tested metabolite PGSes with respect to clinical outcomes assessed in 99,538 participants of the same ancestry enrolled in the All of Us Research Program (AoU)^18^.

**Figure 1:**
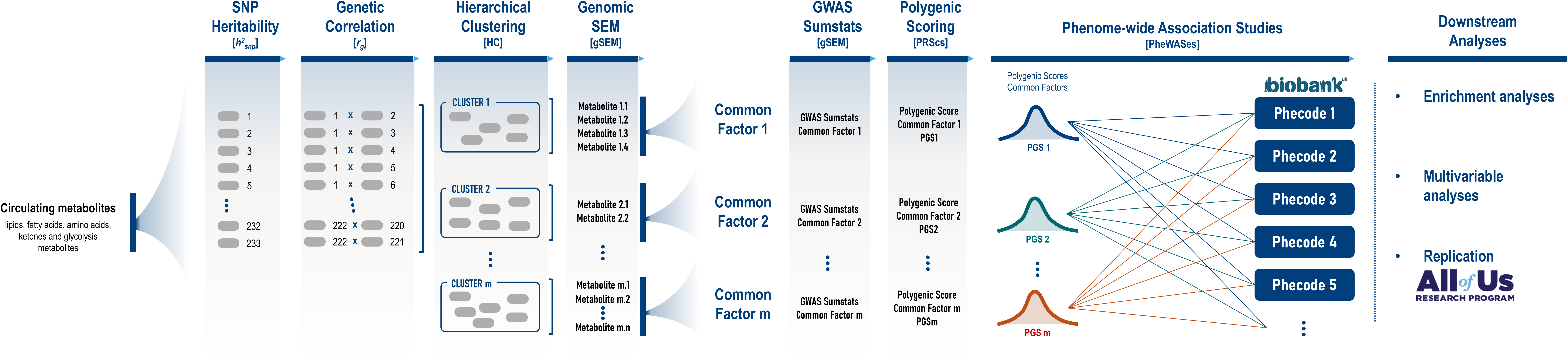
**Study overview.**

## 2. RESULTS

### 2.1 Multivariate modeling of the genetic architecture of circulating metabolome

To characterize within-metabolome pleiotropy, we first identified metabolites with a detectable genetic component and then quantified their shared genetic architecture. After estimating SNP-based heritability (h^2^_SNP_) using previously generated genome-wide association statistics^10^, we identified 222 heritable circulating metabolites (h^2^_SNP_ p<0.05) out of the 233 investigated (Supplementary Table 1) and conducted genetic correlation (rg) analysis, identifying 13,252 pair-wise relationships surviving Bonferroni correction for multiple testing (p<2.04×10^−6^; Supplementary Table 2). These showed a bimodal distribution with approximately 38% of the Bonferroni-significant metabolite pairs having |rg|> 0.75 (Supplementary Figure 1). While the majority of the high genetic correlations were observed within the same metabolome domain, we also identified genetically correlated cross-domain metabolite pairs with |rg|> 0.75 related to glycoprotein acetyls (GlycA, inflammation) with respect to metabolites within the chylomicrons-VLDL (very-low-density lipoprotein) domain (N=18; e.g., “Free cholesterol in very large VLDL”, rg=0.75, p=1.22×10^−64^), and related to isoleucine levels (amino acids) with respect to metabolites within the following domains: chylomicrons-VLDL (N=23; e.g., “Total lipids in medium VLDL”, rg=0.77, p=5.28×10^−2^^50^), other lipids (N=1; “ratio of triglycerides to phosphoglycerides”, rg=0.76, p=8.51×10^−194^), and HDL (high-density lipoprotein; N=2; “Free cholesterol to total lipids ratio in large HDL”, rg=-0.75, p=4.01×10^−94^; “Total cholesterol to total lipids ratio in large HDL”, rg=-0.75, p=1.37×10^−41^). We also observed that all heritable metabolites except tyrosine (N=221) showed at least one significant genetic correlation across the metabolome spectrum assessed by the Nuclear Magnetic Resonance (NMR) metabolomics platform available from Nightingale Health^10^, while glucose showed genetic correlation with only valine (rg=0.29, p=1.09×10^−6^).

Because of the widespread pleiotropy observed across the metabolome spectrum (Supplementary Table 2), we performed hierarchical clustering based on the genetic correlation observed to identify genetically defined metabolomic clusters. Considering these 221 metabolites (Supplementary Table 1), we identified 41 clusters comprising 151 metabolites that showed consistent clustering across four different linkage methods (Supplementary Table 3, Supplementary File 1). Then, we used genomic structural equation modeling (gSEM)^16^ to characterize the latent common factor representing the shared genetic component across metabolites within the same cluster. Common-factor genome-wide association statistics were successfully estimated for 16 of the 41 clusters, with one latent factor per cluster (Supplementary Table 3). For the remaining 25 clusters, latent common factors could not be estimated because of very high genetic correlations among metabolites (absolute rg>0.95). To represent them, we selected as a proxy of the common factor underlying the cluster the metabolite with the highest h^2^_SNP_ z-score (Supplementary Table 3), since this is expected to provide the highest statistical power for the follow-up analyses.

Using a PRS-CS approach^19^, we calculated PGSes related to 58 metabolome-related traits (Supplementary Table 4), which correspond to: 16 metabolomic clusters (factor-PGSes), 25 metabolites used as proxies for the clusters where a common factor could not be estimated because of the high genetic correlation among their metabolites (cluster-PGSes), and 17 biologically relevant metabolites selected that were independent of the genetically inferred clusters (selected-PGSes). The PGSes investigated permitted us to investigate a broad range of metabolomic domains, including amino acids, fatty acids, fluid balance, glycerides, inflammation, ketone bodies, and lipoproteins.

### 2.2 Phenome-wide associations of metabolomic polygenic scores

Testing the 58 metabolomic PGSes with respect to 639 phecodes (i.e., clinically meaningful outcomes derived from electronic health records) assessed in 361,855 unrelated UKB participants of European descent, we identified 4,328 associations (Figure 2; Supplementary Figure 2, Supplementary Table 5) surviving false discovery rate correction (FDR q<0.05) accounting for the numbers of tests performed (N=37,062). GlycA PGS showed the highest number of FDR-significant associations (N=245, Supplementary Figure 3), with hyperlipidemia being the most statistically significant (OR=2.17, 95% CI [2.06, 2.29], p=5.72×10^−183^). Considering the 17 phecode categories investigated, GlycA PGS showed the most significant associations across ten of them: other mental disorder (mental disorders); poisoning by antibiotics (injuries & poisonings); other arthropathies (musculoskeletal); abdominal pain (symptoms); chronic bronchitis (respiratory); other anemias (hematopoietic); psoriasis and related disorders (dermatologic); bacterial infection (infectious diseases); benign neoplasm of uterus (neoplasms); and obstetrical/birth trauma (pregnancy complications). With respect to the other phecode categories, the most statistically significant associations were observed for hypercholesterolemia (endocrine & metabolic) with respect to “Very-small, small & large VLDL components” PGS; hereditary retinal dystrophies (sense organs) with respect to glucose PGS; other peripheral nerve disorders (neurological) with respect to tyrosine PGS; chronic renal failure (genitourinary) and celiac disease (digestive) with respect to creatinine PGS; and coronary atherosclerosis (circulatory system) and congenital anomalies of great vessels (congenital anomalies) with respect to “Total cholesterol & esters in small VLDL” PGS.

**Figure 2.**
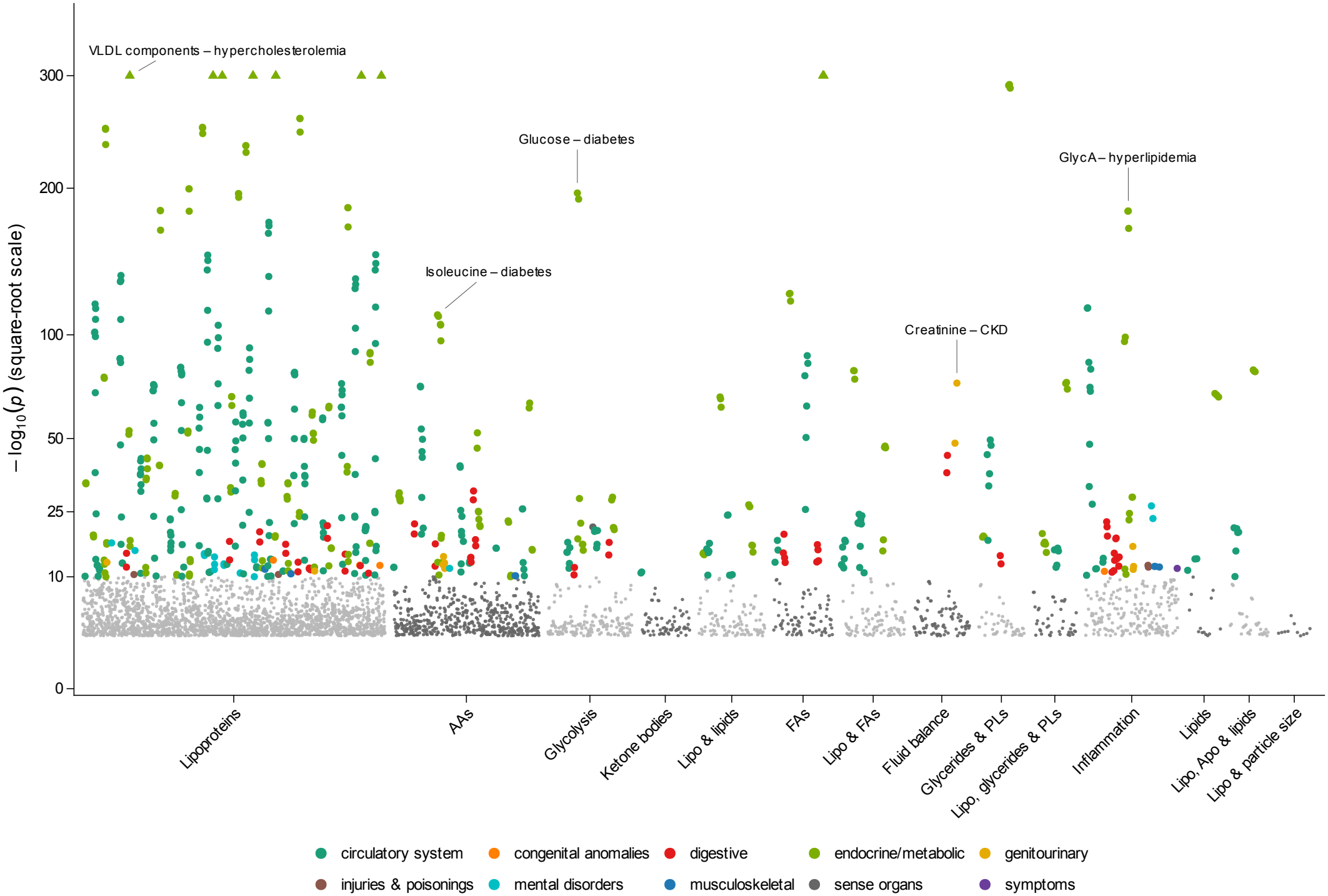
**Phenome-wide associations of metabolomic polygenic scores in the UK Biobank. Each point represents an association between a metabolomic PGS and a phecode**. Only associations surviving false discovery rate correction (FDR q < 0.05) are shown. PGSes are grouped on the x axis by metabolomic PGS categories. The y axis shows −log10(p) on a square-root scale. Coloured points indicate associations with −log10(*p*) > 10, coloured by phecode category; grey points indicate associations with −log10(*p*) ≤ 10. Triangles indicate associations with *p* < 1×10^−300^, plotted at −log10(*p*) = 300. Selected associations discussed in the text are labelled. AAs, amino acids; Apo, apolipoproteins; CKD, chronic kidney disease; FAs, fatty acids; GlycA, glycoprotein acetyls; Lipo, lipoprotein subclasses; PGS, polygenic score; PLs, phospholipids; VLDL, very-low-density lipoprotein.

We then examined which phecodes were associated with the largest number of PGSes within each phecode category, as an indication of outcomes broadly linked to metabolome genetics. Several of these phecodes also showed the highest number of PGS associations within their phecode category (e.g., hypercholesterolemia, associated with 56 of the 58 PGSes; other arthropathies, N=32; other mental disorder, N=31; abdominal pain, N=19). Additional phecodes showing the highest number of PGS associations within their categories included ischemic heart disease (N=50), cholelithiasis and cholecystitis (N=34), iron deficiency anemias (N=22), complications of cardiac/vascular device/implant/graft (N=22), respiratory abnormalities (N=20), sleep apnea (N=19), uterine leiomyoma (N=15), postoperative infection (N=14), obstetrical/birth trauma (N=12), and chronic ulcer of skin (N=10).

Among FDR-significant associations, we also observed several large-magnitude associations between metabolomic PGSes and the health outcomes investigated (Figure 3). The largest positive association was observed between the creatinine PGS and type 1 diabetes with renal manifestations (OR=8.75, 95% CI [3.36, 22.81], p=9.07×10^−6^), consistent with creatinine being a marker of kidney function, while the largest inverse relationship was between the phenylalanine PGS and celiac disease (OR=0.22, 95% CI [0.17, 0.28], p=6×10^−32^). Other interesting large-magnitude associations included the “LDL & IDL triglycerides” PGS with dementia with cerebral degenerations; the “Lactate & Pyruvate” PGS with emphysema; the albumin PGS with benign neoplasm of ovary; and the tyrosine PGS with Gram negative septicemia (Figure 3).

**Figure 3:**
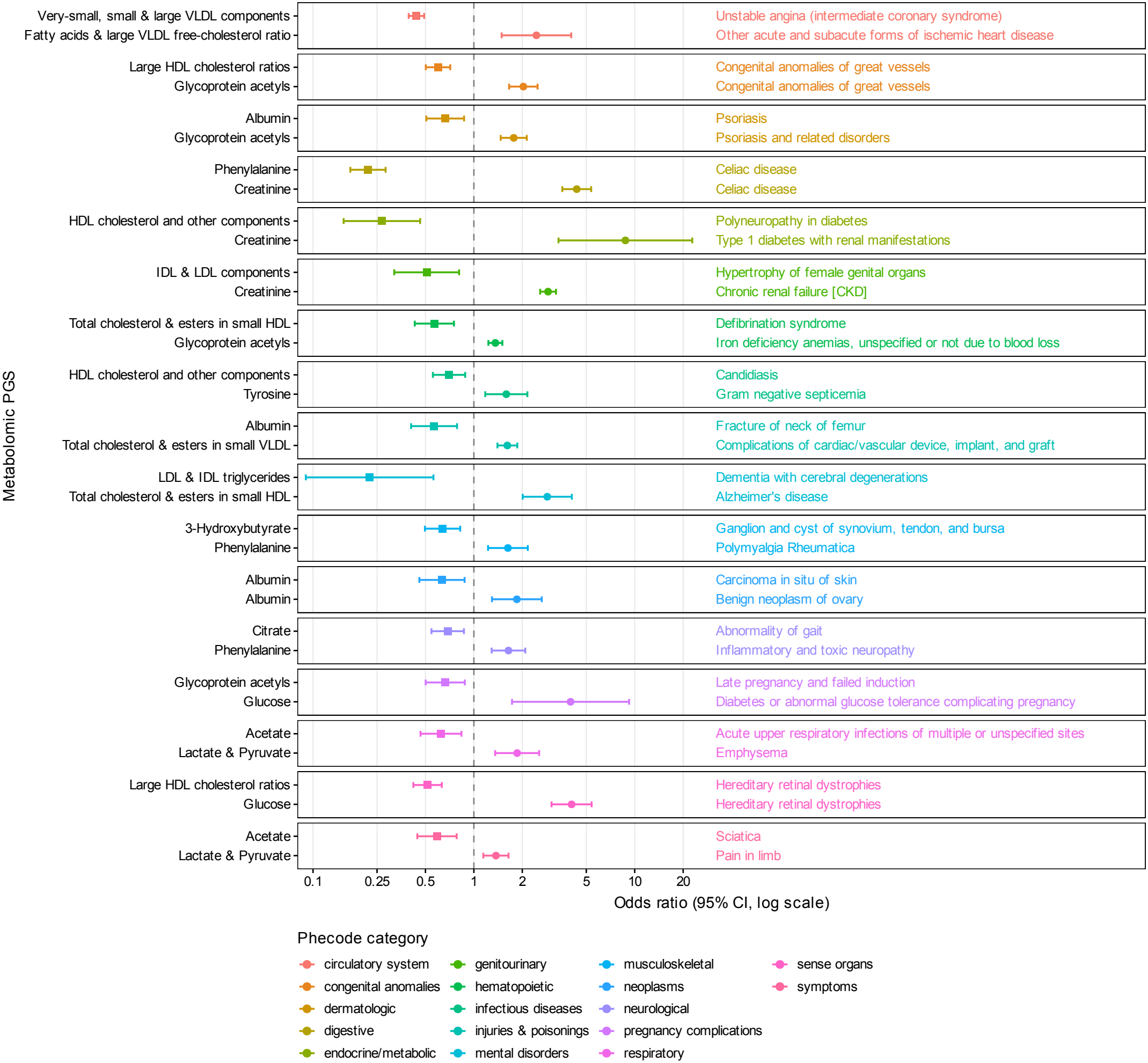
Largest positive and inverse effects of metabolomic polygenic scores (PGS) within each phecode category. Forest plot showing, for each of the 17 phecode categories, the FDR-significant PGS–phecode association with the highest odds ratio (circles) and the one with the lowest odds ratio (squares). Horizontal bars show odds ratios (ORs) 95% confidence intervals (CIs), estimated with logistic regression adjusted for age, sex and the top 10 within-ancestry principal components. Each row is labelled on the left with the metabolomic PGS and on the right with the associated phecode. The *x*-axis is on a log scale, and the dashed vertical line marks OR = 1.

### 2.3 Phecode category enrichments across metabolomic polygenic scores

To characterize further the dynamics underlying the phenome-wide associations observed, we tested whether the FDR-significant phecode associations with each PGS were overrepresented in specific phecode categories. Applying a hypergeometric test, we identified FDR-significant enrichments with respect to 89 PGS–phecode category pairs (Figure 4, Supplementary Table 6). In line with the expected role of metabolome variation, we observed that the majority of PGSes were enriched for association with phecodes related to the circulatory system (PGS N=37; e.g., “Free cholesterol & phospholipids in very-small VLDL” PGS enrichment=3.81, p=6.96×10^−21^) and to the endocrine/metabolic category (N=28; e.g., glucose PGS enrichment=5.21, p=1.29×10^−12^). However, we also observed enrichments of associations with other phecode categories. Interestingly, eight PGSes showed FDR-significant overrepresentation in congenital anomalies, with the top enrichments being the PGSes related to “ApoB, remnant cholesterol & very-small VLDL” (enrichment=11.41, p=0.001) and “Omega-3 fatty acids” (enrichment=9.98, p=0.002). Another intriguing finding was that related to musculoskeletal outcomes, which showed an overrepresentation of phecode associations with five metabolomic PGSes, among which the histidine PGS was the most significant (enrichment=5.00, p=2.03×10^−5^).

**Figure 4:**
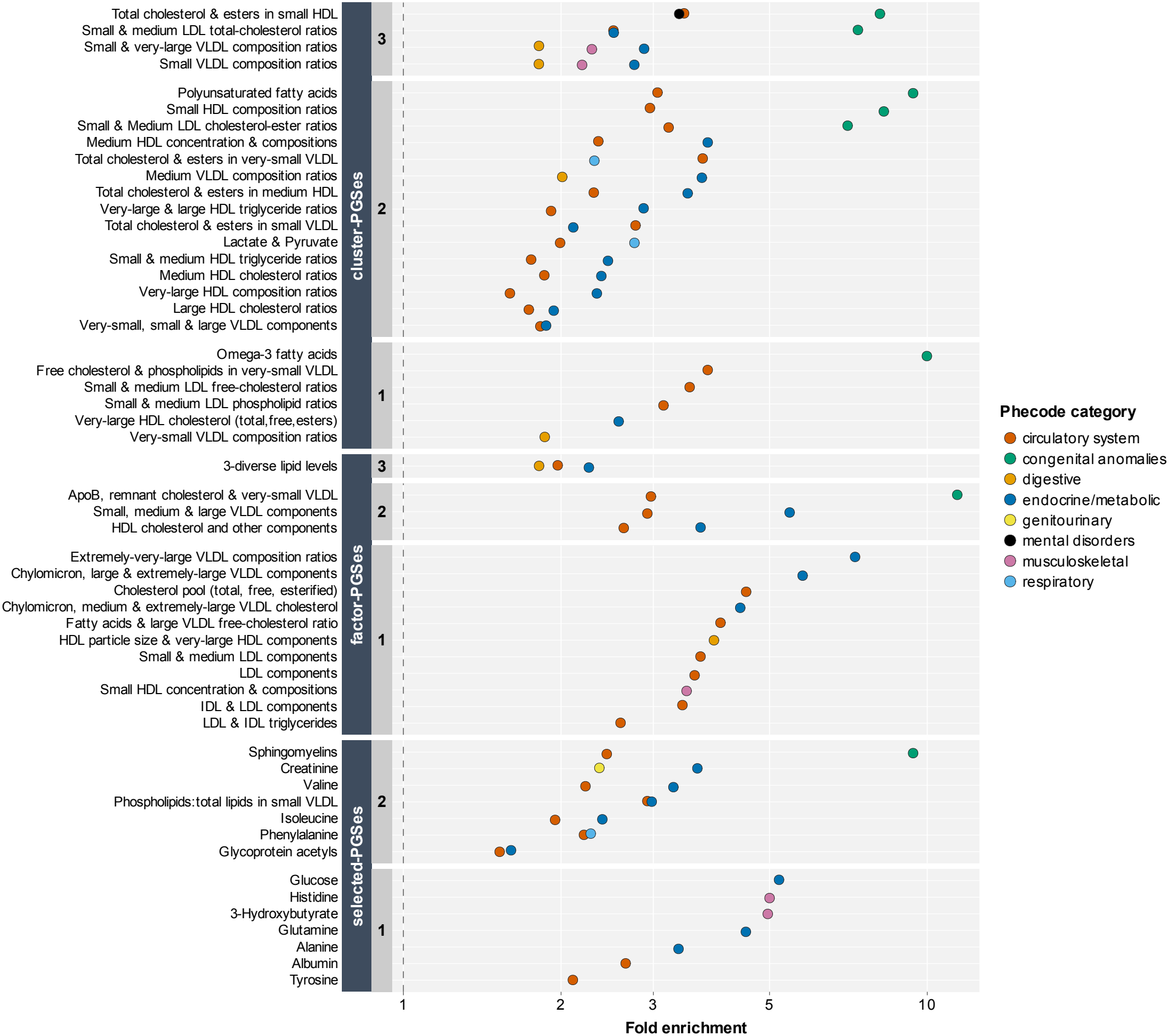
Phecode categories over-represented among metabolomic PGS associations. The *x* axis represents fold enrichment, in a log scale, of false discovery rate (FDR)-significant associations between polygenic scores (PGS) and phecodes in the UK Biobank. The dashed line marks fold enrichment = 1. Enrichment was tested with a hypergeometric test, and only FDR *q* < 0.05 are shown. Points are coloured by phecode category. Each PGS was enriched for one to three phecode categories. PGSes are grouped by type (cluster-, factor- and selected-PGSes, outer strip), and within each type by the number of phecode categories they are enriched for (3, 2 or 1, inner strip). Within each group, PGSes are ordered by fold enrichment.

### 2.4 Modeling multiple polygenic score associations within phecode category

To assess independent effects within the same phecode category, we performed a multivariable logistic regression analysis with respect to metabolomic PGSes that showed FDR-significant enrichments for phecode associations related to the circulatory system, congenital anomalies, digestive, endocrine/metabolic, musculoskeletal, and respiratory domains (Figure 4; Supplementary Table 6). Modeling multiple metabolomic PGSes jointly, we identified 255 PGS–phecode associations that survived Bonferroni correction for the enriched PGS count per category (Figure 5A; Supplementary Figure 4; Supplementary Table 7). Many of them (65%) did not show statistically significant differences between multivariable and univariable estimates (difference-p>0.05). However, 52 PGS-phecode associations showed multivariable estimates that were attenuated compared with the univariable estimates. This attenuation was present for both circulating metabolites modeled through hierarchical clustering and those selected for their biological relevance. For instance, in the endocrine/metabolic category, attenuation was observed for the effects of the “Total cholesterol & esters in small VLDL” PGS on hyperlipidemia (multivariable OR=1.78 vs. univariable OR=3.05, difference-p=4.28×10^−19^). Similarly, in the circulatory system category, the effect of the GlycA PGS on coronary atherosclerosis was attenuated (multivariable OR=1.32 vs. univariable OR=1.88, difference-p=3.28×10^−8^). We also observed five PGS-phecode associations in which the multivariable estimates were larger than the univariable estimates. These were related to the circulatory system (e.g., “Free cholesterol & phospholipids in very-small VLDL” PGS on hypertension: multivariable OR=1.34 vs. univariable OR=1.15, difference-p=0.004) and digestive outcomes (e.g., “Very-small VLDL composition ratios” PGS on non-celiac intestinal malabsorption: multivariable OR=2.90 vs. univariable OR=1.85 difference-p=0.011). We also identified 32 associations (13%) whose effect direction differed between the multivariable and univariable analyses. These were all related to the circulatory system and the endocrine/metabolic category, with the most statistically significant differences related to the “Very-large & large HDL triglyceride ratios” PGS (e.g., hyperlipidemia multivariable OR=0.85 vs. univariable OR=2.06, difference-p=1.33×10^−56^; hypertension multivariable OR=0.86 vs. univariable OR=1.37, difference-p=4.58×10^−29^). Most PGSes showed low collinearity within each model (median variance inflation factor (VIF) across categories, 1.0–3.7), while high VIFs (>10) were limited to pairs of highly genetically correlated lipoprotein PGSes (Supplementary Table 8).

**Figure 5:**
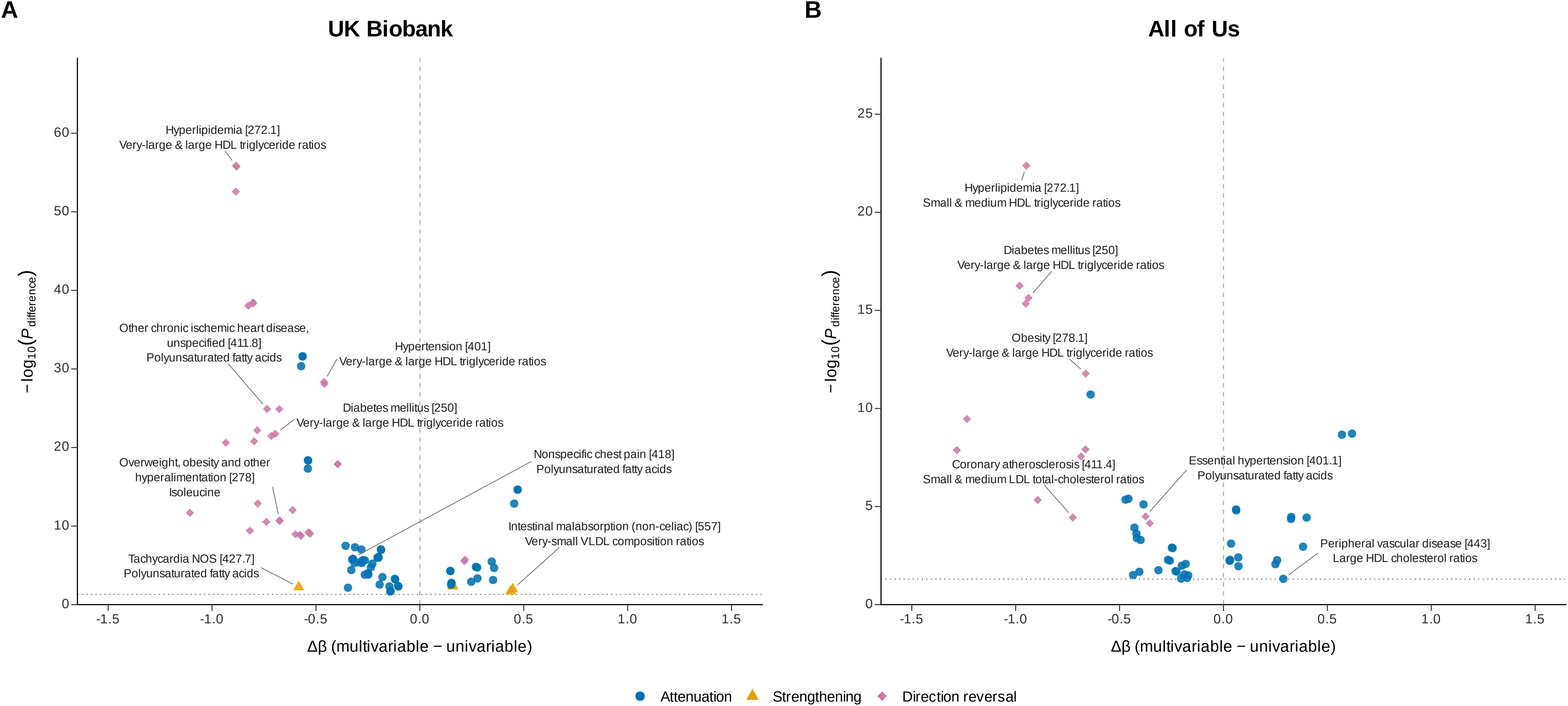
Differences between univariable and multivariable associations of metabolomic polygenic scores (PGS) with disease phenotypes. Volcano plots show results for (A) UK Biobank and (B) All of Us Research Program. Each point represents a PGS–phecode association with a statistically significant difference between model estimates (p<0.05). The x-axis shows the change in the log-odds coefficient (Δβ = β_multivariable − β_univariable), and the y-axis shows −log₁₀ of the corresponding comparison P value. Pink diamonds indicate effect direction reversal. Attenuation (blue circles) and strengthening (orange triangles) denote decreases and increases, respectively, in the absolute coefficient magnitude without a sign change.

### 2.5 Association between metabolomic polygenic scores and phecodes in the All of Us Research Program

To assess the generalizability of the PGS-phecode associations observed in UKB, we investigated metabolomic PGS in 99,538 AoU participants of European descent. This analysis was limited to 1,614 PGS-phecode pairs available in AoU and that survived FDR-multiple testing correction and contributed to the phecode-category enrichments observed in UKB. Supplementary Table 9 reports the 224 phecodes tested in AoU and their related concept IDs. Of these, 663 (41%) survived FDR multiple testing correction, all with effect directions concordant with those observed in UKB (Supplementary Table 10). Replication rates (the proportion of UKB PGS–phecode associations tested in AoU that survived FDR correction in AoU) varied across phecode categories in line with the absolute effect sizes observed in UKB for the PGS-phecode pairs available in UKB. Indeed, the replication rate for PGS–phecode associations related to the circulatory system (389/953; 41%) was similar to the overall replication rate, consistent with the similarity between the median absolute effect size for this category in UKB and that of the overall distribution (circulatory-system median absolute beta=0.301 vs. overall median absolute beta=0.294). Conversely, differences in UKB effect sizes may have contributed, at least in part, to the deviations from the overall replication rate observed for other categories. Associations related to the endocrine/metabolic category, which had larger effects in UKB, showed a statistically higher replication rate in AoU (UKB median absolute beta=0.343; AoU replication rate=256/428, 60%; Fisher’s exact test p<0.0001). In contrast, associations with smaller UKB effects showed lower replication rates, including those related to digestive outcomes (UKB median absolute beta=0.206; AoU replication rate=6/112, 5%; Fisher’s exact test p<0.0001), musculoskeletal disorders (UKB median absolute beta=0.181; AoU replication rate=0/48, 0%; Fisher’s exact test p<0.0001), respiratory diseases (UKB median absolute beta=0.247; AoU replication rate=8/45, 18%; Fisher’s exact test p=0.001), and congenital anomalies (UKB median absolute beta=0.258, replication rate=0/8, 0%; Fisher’s exact test p=0.024).

Considering the most significant AoU association for each metabolomic PGS, we observed several expected relationships (Supplementary Table 10). For instance, the glucose PGS was associated with diabetes mellitus, as were the isoleucine and alanine PGSes. The GlycA and valine PGSes showed their strongest associations with type 2 diabetes. Another expected relationship involved hyperlipidemia, which was the strongest phecode association for several lipid-related PGSes (e.g., “Total cholesterol & esters in small VLDL” and “Small & medium LDL total-cholesterol ratios”).

In AoU, we also performed a multivariable logistic regression analysis to assess the independent effects of metabolomic PGSes within the same phecode category (Figure 5B, Supplementary Table 11). A total of 118 PGS–phecode associations remained Bonferroni-significant after accounting for the enriched PGS count per category. As in UKB, many PGS–phecode associations (55%) showed no statistically significant difference between multivariable and univariable estimates (difference-p>0.05). Conversely, 40 PGS–phecode associations showed a reduction in effect size. For instance, the effect of the “Total cholesterol & esters in small VLDL” PGS on hyperlipidemia was attenuated after accounting for other metabolomic PGSes (multivariable OR=1.62 vs. univariable OR=3.06, difference-p=1.94×10^−11^). In addition, we identified PGS–phecode associations whose effect direction differed between the multivariable and univariable models. Similarly to UKB, the AoU analysis showed inverse associations of the “Very-large & large HDL triglyceride ratios” PGS with obesity, diabetes mellitus, and related conditions in the multivariable model, but positive associations in the univariable model.

## 3. DISCUSSION

Previous studies have mapped the genetic architecture of circulating metabolites, identifying many loci^5–8,10^ and characterizing their genetic overlap with human traits and diseases^9,11,12,15^. Metabolite PGS-based PheWAS have also been performed, linking genetically predicted metabolite levels to hundreds of clinical outcomes^20–22^. To expand on these previous findings, we modeled the pleiotropy of the metabolome spectrum and used multivariable models to separate metabolite-specific associations from those shared within and across metabolome domains. Investigating 222 heritable metabolites, we defined 58 PGSes related to 13 metabolome domains and tested them with respect to 17 disease categories. While we identified 4,328 PGS-disease associations, modeling related PGSes jointly permitted us to distinguish metabolite-specific effects from those influenced by the pleiotropy across metabolites. Additionally, we observed that AoU replication rates of UKB associations reflected the variation in metabolite-PGS effect sizes across phecode categories, with the highest rate for endocrine/metabolic outcomes (55%).

Several of our findings recapitulated established biology, supporting the validity and robustness of our approach. First, the glucose PGS was strongly associated with diabetes mellitus and type 2 diabetes (T2D) in both UKB and AoU (OR=3.47–3.57), with even larger effects in UKB for complications such as diabetic retinopathy (OR=4.36) and T2D with ophthalmic manifestations (OR=6.85), consistent with the well-established association between genetically elevated glycaemia and microvascular complications^23,24^. Second, supporting the biological coherence of the genetically defined clusters, most PGSes associated with hypercholesterolemia (36/56) and coronary atherosclerosis (34/49) were lipoprotein-related, in line with the involvement of ApoB-containing lipoproteins in atherosclerosis^25,26^. Third, supporting robustness across biobanks, key UKB associations were also observed in AoU. The creatinine PGS was associated with renal failure in UKB (OR=1.88) and AoU (OR=1.62), consistent with genetic predisposition to lower kidney function increasing kidney failure risk^27^. Similarly, the PGSes for the branched-chain amino acids (BCAAs) isoleucine and valine, and for alanine, were associated with T2D in both biobanks, although it remains debated whether BCAAs causally contribute to T2D^28^ or mainly reflect insulin resistance^29,30^. The replication of these well-established associations provides a solid basis for interpreting our novel findings.

Among the novel insights, the GlycA PGS was the most pleiotropic score across the phenome, with associations across all phecode categories tested. GlycA is a composite NMR signal arising from the N-glycan side chains of several acute-phase glycoproteins, mostly synthesized in the liver, which rises with both acute and chronic inflammation^31^. Circulating GlycA predicts cardiovascular disease (CVD)^32,33^, T2D^34^, chronic inflammatory conditions^33^ and severe infections^31^, as well as incident hospitalisation and mortality across many organ systems^35^. Extending these findings to the genetic level, our study is, to our knowledge, the first to show that genetically inferred GlycA is linked to diseases related to multiple biological systems. Because genetically inferred metabolite levels are less exposed to reverse causation than measured levels, GlycA PGS associations may reflect a role of GlycA-related inflammation in disease etiology. However, GlycA was strongly genetically correlated with 18 VLDL-related metabolites (|rg| > 0.75), suggesting that part of its genetic signal overlaps hepatic lipoprotein metabolism. This suggests a shared basis for systemic inflammation and triglyceride-rich lipoprotein metabolism, consistent with the hepatic origin of both GlycA glycoproteins and VLDL^31^ and with the presence of lipid-associated loci among the genetic determinants of plasma protein N-glycosylation^36^. Similarly, isoleucine was strongly genetically correlated with 23 VLDL-related metabolites (|rg| > 0.75), one other lipid metabolite, and two HDL metabolites (inversely), in line with a bidirectional relationship between circulating BCAAs and dyslipidaemia^29^. Such cross-domain genetic correlations imply that the disease associations of one metabolite PGS may partly reflect the genetics of another, which our multivariable models allowed us to account for. When modeled jointly with lipoprotein PGSes, many GlycA PGS associations remained significant in both UKB and AoU. This indicates a genetic component independent of the lipoprotein PGSes included in the model, although attenuation was most pronounced for lipid disorders (e.g., hyperlipidemia, OR=2.17 vs 1.23). In contrast, the association of the isoleucine PGS with obesity reversed direction (OR=1.43 vs 0.73), suggesting a complex interplay related to this metabolite association.

Overall, joint modelling of metabolome PGSes highlighted the complex dynamics underlying the associations observed. The most consistent case was the “Very-large & large HDL triglyceride ratios” PGS, which was positively associated with obesity and T2D in univariable models but inversely once modeled jointly, in both UKB (e.g., T2D, OR=1.55 vs 0.76) and AoU (OR=1.81 vs 0.70). Its univariable associations are consistent with the TG:HDL-C ratio being a marker of insulin resistance, whose genetic determinants are linked to diabetes and related cardiometabolic diseases^37,38^, whereas the opposite direction after adjustment for the other lipoprotein PGSes recalls paradoxical findings in which genetically raised triglyceride levels did not increase T2D risk^39^ and a triglyceride-lowering variant increased it^40^. Thus, the pleiotropy across circulating metabolites influences their genetic relationships with health outcomes, highlighting more complex interplays between different risk factors than usually considered. However, the interpretation of these shifts depends on how the correlated metabolites relate to one another. Joint modelling isolates metabolite-specific contributions when correlated metabolites are separate causes of the outcome, but when one metabolite acts through another, adjusting for the second also removes part of the first metabolite’s own pathway. These data cannot distinguish between these situations.

While PGS enrichments for cardiometabolic associations observed in UKB were supported by AoU replication, two UKB results were not confirmed. First, eight lipid-related PGSes were enriched for congenital anomaly phecodes, including the “ApoB, remnant cholesterol & very-small VLDL” (11.4-fold), omega-3 fatty acids (10.0-fold), polyunsaturated fatty acids (9.4-fold) and sphingomyelins (9.4-fold) PGSes. This could be biologically plausible, because high maternal triglyceride and apolipoprotein levels^41^ and low cholesterol levels^42^ during pregnancy have been associated with congenital heart disease in offspring. Thus, the associations observed may be driven by maternal genetic predisposition. However, none of the 24 congenital anomaly associations replicated in AoU due to the limited power available in this sample. The second UKB finding not replicated in AoU was related to the histidine PGS enrichment (5.0-fold) for musculoskeletal disorders. This relationship is in line with previous evidence linking a higher BCAA-to-histidine ratio to knee osteoarthritis^43^, low serum histidine association with osteoarthritis pain^44^, and with histidine’s role in carnosine-mediated buffering and histamine-related inflammation^45^. Given the lack of replication in AoU, further studies will be needed to confirm these findings.

Regarding the largest effect sizes observed in our study, the strongest inverse association in UKB was between the phenylalanine PGS and celiac disease (OR=0.22, 95% CI 0.17–0.28), with similar effects also observed for the “Lactate & Pyruvate” (OR=0.23) and histidine (OR=0.28) PGSes. Lower circulating amino acid levels have been reported in celiac disease^46^. Although these metabolite-level alterations are usually attributed to intestinal malabsorption, phenylalanine is also involved in immune activation^47^. However, these associations did not replicate in AoU, which may partly reflect differences in case definition or other cohort-specific characteristics.

Another large-effect association was between the glucose PGS and hereditary retinal dystrophies (OR=4.05). This appears to be a novel finding, which is independent of genetic mechanisms related to diabetic retinopathy^48,49^. However, we cannot exclude the impact of phecode misclassification in this result, where diabetic eye disease may have been recorded under hereditary retinal dystrophy codes. The largest positive association in UKB, between the creatinine PGS and type 1 diabetes with renal manifestations (OR=8.75, 95% CI 3.36–22.81), was based on fewer than 100 cases and was expected given that creatinine is used to assess kidney function^50,51^. Other relatively large effects included the “Lactate & Pyruvate” PGS with emphysema (OR=1.86), the albumin PGS with benign neoplasm of the ovary (OR=1.85), the tyrosine PGS with Gram-negative septicemia (OR=1.59), and lipid-ratio PGSes with dementias (OR≈1.7–2.1). Related metabolite alterations have been described in chronic obstructive pulmonary disease (COPD)^52^, ovarian cancer^53^, sepsis^54^ and dementia^55^, but these genetic associations are new, and some contrast with previous findings (e.g., a protective genetic effect of lactate on COPD^56^). Because some of these phecodes were not available in AoU, further studies will be needed to confirm these findings.

Our study has some limitations. First, our design cannot establish causality, since PGS–phecode associations indicate shared genetic influences on metabolites and diseases. Metabolomic PGSes may also capture pleiotropic pathways unrelated to the target metabolite. In addition, some PGSes modelled jointly were highly correlated, which may reduce the precision of their individual estimates in multivariable models. However, the main direction reversals discussed here involved PGSes with low collinearity (VIF < 5) and were replicated in AoU. Second, our PGS analyses were limited to individuals of European ancestry, and the metabolite GWAS was conducted primarily in individuals of European ancestry (88% of the total sample, because of the lack of large metabolome GWAS in diverse population groups. Accordingly, the present findings may not generalize to individuals of other ancestries. Third, data derived from electronic health records can be affected by misclassification and may be influenced by differences in definitions and data sources between UKB and AoU. This may have particularly affected conditions such as congenital anomalies and heterogeneous diagnoses. Fourth, participants enrolled in large biobanks such as UKB and AoU tent to be healthier than the general population^57^, and such participation bias may have influenced some effect estimates. Finally, the metabolites investigated were limited to those available from the Nightingale NMR platform. Other metabolite classes, such as acylcarnitines, bile acids, steroids, and xenobiotics, were therefore not represented in the present study.

In conclusion, by modeling the correlation structure of the circulating metabolome, we show that metabolite pleiotropy extends across the clinical phenome. We further show that related metabolite PGSes can alter each other’s effects, indicating that single-metabolite genetic analyses can misrepresent both the size and the direction of metabolite–disease relationships. These findings support the use of multivariable modeling in metabolomic studies to uncover novel insights into disease predisposition and to expand the understanding of known metabolite-disease relationships. Further studies in diverse populations, together with functional follow-up analyses, will be needed to establish whether the relationships observed in the present study, such as the pleiotropic associations of GlycA, reflect generalizable causal mechanisms underlying disease biology.

## Data Availability

All data produced in the present work are contained in the manuscript

## 4. METHODS

Because this study used de-identified, previously collected data, it did not require institutional review board (IRB) approval. Specifically, the UKB obtained Research Tissue Bank approval from its ethics committee, which covers the proposed use of the resource. AoU data were accessed through a data passport model, by which authorized users do not need IRB review for individual studies. The research complies with all relevant ethical regulations, and the study was conducted in accordance with the Declaration of Helsinki.

### Study populations

Individual-level data were derived from UKB^17^ and AoU^18^. In UKB, we leveraged information regarding health outcomes and genetic variation of 361,855 unrelated participants of genetically inferred European ancestry. Details regarding UKB quality control of genome-wide data, genetic inference of ancestry, and assessment of genetic relatedness were previously reported by the Pan-UKB Initiative^58^. UKB phenotypic information was derived from electronic health record (EHR) data extracted from hospital inpatient records, cancer registries, death registries, self-reported medical conditions, and primary care records. They were then mapped to phecodes (i.e., EHR-derived phenotypes designed to capture clinically meaningful concepts for research^59^) using publicly available algorithms^60^. In total, 1,693 unique phecodes were extracted in UKB. To maximize statistical power and reduce potential bias due to extreme case–control imbalance, we focused on 612 phecodes with more than 1,000 cases among unrelated UKB participants of European ancestry (N=361,855). However, we further reviewed the excluded phecodes and decided to include in our study 27 phecodes with fewer than 1,000 cases, because of their biological relevance to circulating metabolites (Supplementary Table 12). In total, we analyzed 639 UKB phecodes (Supplementary Table 13).

Leveraging the AoU Curated Data Repository (CDR) version 8, we analyzed 99,538 participants of genetically inferred European descent. AoU whole-genome sequencing data were extracted using the Allele Count/Allele Frequency (ACAF) threshold callset, with the associated quality control criteria and ancestry inference described previously^61^. Additionally, we excluded variants with a call rate below 95%, a minor allele frequency (MAF) below 1%, and a Hardy-Weinberg equilibrium P-value below 1×10^−6^ to ensure data integrity. Concept IDs available from the SNOMED (Systematized Nomenclature of Medicine) classification system^62^ were mapped to phecodes to ensure comparability between UKB and AoU EHR data. In total, we investigated 224 AoU phecodes (Supplementary Table 9) to follow up the UKB analyses.

We utilized genome-wide association statistics generated from a previous trans-ancestry meta-analysis of 33 cohorts (not including the UKB and AoU), with a total sample size of 136,016 individuals, most of whom were of European ancestry (27 cohorts; N = 120,241)^10^. These were participants with different characteristics who underwent diverse sample collection strategies (e.g., serum, plasma, fasted, and nonfasted). Most of these cohorts were general population samples not enriched for any particular condition. In total, this previous GWAS meta-analysis investigated 233 metabolic biomarkers quantified using nuclear magnetic resonance (NMR) spectroscopy^10^.

### SNP-based heritability and genetic correlation analyses

We used linkage disequilibrium (LD) score regression (LDSC) to estimate SNP-based heritability (h^2^_SNP_) for each metabolite^63^ and then to estimate genetic correlations among pairwise combinations of metabolites with h^2^_SNP_ p<0.05. Bonferroni correction was applied to define the statistical significance of genetic correlation estimates, accounting for the number of tests performed (24,531 pairwise combinations, p<2.04×10^−6^).

### Hierarchical clustering & genomic structural equation modeling

Considering metabolites with at least one statistically significant genetic correlation, we performed a hierarchical clustering analysis using 1−|*r_g_*| as the distance measure. Because hierarchical clustering results can depend on the linkage criterion used, we applied four linkage methods. These included complete linkage (i.e., the distance between two clusters is the distance between their farthest pair of members), average linkage (i.e., the distance between two clusters is the mean of all pairwise distances between members), Ward’s method (i.e., the clustering is based on the smallest increase in total within-cluster error sum of squares), and Ward’s R-legacy method (i.e., the clustering is based on the smallest increase in total within-cluster error sum of squares, without squaring the input distances). For each method, clusters were defined using 5% of the maximum tree height as the threshold. We then compared metabolite cluster assignments across the four linkage methods. Metabolites were retained for the genomic SEM analyses only if they consistently co-clustered with the same group of metabolites across all four methods. We estimated genome-wide association statistics for each cluster using the commonfactor model implemented in gSEM^16^. SNP effects were then harmonized and standardized using the sumstats function, with the 1000 Genomes Phase 3 European-descent populations as the reference panel^64^.

### Polygenic scoring

Polygenic score weights were estimated using PRS-CS-auto, where the global shrinkage parameter is learned from the data^19^. European-descent populations of the 1000 Genomes Project Phase 3 were used as the LD reference panel, given that most participants (88%) included in the metabolite GWAS meta-analysis were of European ancestry^10^. For PGSes estimated using genome-wide association statistics derived from gSEM commonfactor model, the sample size associated with each latent factor was estimated as previously described^16^, while the sample size reported in the original study^10^ was used for the remaining PGS calculations. The resulting PRS-CS posterior SNP effect estimates were then used to calculate the 58 PGSes in UKB and AoU. Individual-level PGSes were generated by concatenating the chromosome-specific PRS-CS output files and applying the PLINK score function^65^ to sum effect-allele dosages weighted by their corresponding posterior effect estimates.

### Phenome-wide analysis

We conducted a phenome-wide analysis testing the 58 PGSes with respect to UKB and AoU phecodes (discovery and replication, respectively). A logistic regression model was used, with the phecode as the outcome. The PGS effect with respect to each phecode was adjusted for age, sex, and the top 10 within-ancestry principal components. Within each cohort, FDR correction was applied to account for the number of PGS–phecode association tests performed. Using a hypergeometric test, we assessed whether PGSes showed a statistical overrepresentation of phecode associations within specific categories. Considering PGSes enriched for the same phecode category, we performed multivariable logistic regression analyses, testing them with respect to the associated phecodes included in that category. In the multivariable regression model, PGS effects on each phecode were modeled accounting for age, sex, and the top 10 within-ancestry principal components. Multicollinearity among PGSes included in the same multivariable model was assessed using VIFs. For each PGS, we estimated the proportion of its variance explained by the other PGSes in the same model, together with age, sex, and the top 10 within-ancestry principal components (R²), and calculated the VIF as 1/(1−R²). VIF values above 5 and 10 were considered indicative of moderate and high multicollinearity, respectively^66^. AoU replication rate was defined as the proportion of UKB PGS–phecode associations tested in AoU that survived FDR correction in AoU. Replication rates were compared across phecode categories using Fisher’s exact test.

## DATA AVAILABILITY

UKB data are available at https://www.ukbiobank.ac.uk/. AoU data are available at https://workbench.researchallofus.org/. Genome-wide association statistics of circulating metabolites are available at https://www.ebi.ac.uk/gwas/ (Study accession IDs from GCST90301941 to GCST90302173).

## CODE AVAILABILITY

LDSC, https://github.com/bulik/LDSC; gSEM, https://github.com/GenomicSEM/GenomicSEM; PRS-CS, https://github.com/getian107/PRScs; R Project for statistical computing, https://www.r-project.org/.

## ACKNOWLEDGMENT

This study was supported by the Johanne and Einar Eilertsen Research Fund in Memory of their Son Johan Eilertsen. RP acknowledges support from the National Institute of Mental Health (RF1 MH132337). LS and VL were funded by the PRECISE-DIA and TRUST-AI4D (TMS2023TMT02, 2022/14303-ANS) Trond Mohn Research Foundation grants, and Bergen Research Foundation (BFS811294). JH acknowledges support from the American Foundation for Suicide Prevention (PDF-0-065-23). The research using UKB resources has been conducted under application 58146. The AoU is supported by the National Institutes of Health, Office of the Director: Regional Medical Centers (1 OT2 OD026549, 1 OT2 OD026554, 1 OT2 OD026557, 1 OT2 OD026556, 1 OT2 OD026550, 1 OT2 OD 026552, 1 OT2 OD026553, 1 OT2 OD026548, 1 OT2 OD026551, 1 OT2 OD026555); IAA (AOD 16037); Federally Qualified Health Centers (HHSN 263201600085U); Data and Research Center (5 U2C OD023196); Biobank (1 U24 OD023121); The Participant Center (U24 OD023176); Participant Technology Systems Center (1 U24 OD023163); Communications and Engagement (3 OT2 OD023205 and 3 OT2 OD023206) and Community Partners (1 OT2 OD025277, 3 OT2 OD025315, 1 OT2 OD025337 and 1 OT2 OD025276).

