## Supplementary Methods and Supplementary Figures for "Multivariate Genome-wide Modeling Reveals Widespread Pleiotropy Linking Circulating Metabolites to Human Diseases"

Correspondence to [renato.polimanti@yale.edu](mailto:renato.polimanti@yale.edu); [valeriya.lyssenko@uib.no](mailto:valeriya.lyssenko@uib.no)

### 1. METHODS

#### Hierarchical clustering, gSEM and polygenic scoring

For metabolites with at least one significant pairwise genetic correlation after correction for multiple comparisons, hierarchical clustering of the genetic correlation matrices was performed using $1-\mid r_{g}\mid$ as the distance measure. Because hierarchical clustering results can depend on the linkage criterion used, we applied four linkage methods: average, Ward.D, Ward.D2, and complete linkage. For each method, clusters were defined using 5% of the maximum tree height as the height threshold. We then compared metabolite cluster assignments across the four linkage methods. Metabolites were retained for the genomic SEM analyses only if they consistently co-clustered with the same group of metabolites across all four methods.

Then, we used the common factor GWAS framework implemented in genomic SEM^1^ to estimate GWAS summary statistics for latent factors representing the shared genetic component of metabolites within each cluster. In this framework, genetically correlated metabolites are modeled as indicators of a latent common factor, and each SNP is tested for its association with this factor, generating SNP effect estimates for the shared genetic component of the cluster.

This pipeline involved four main steps. First, GWAS summary statistics for the retained metabolites were processed using the munge function before running the multivariable version of LDSC used as input to genomic SEM^1^. The munge function aligns GWAS effects to the same reference allele and restricts the analysis to HapMap3 SNPs and SNPs with INFO > 0.9. Second, multivariable LDSC regression was performed using the munged summary statistics to estimate the genetic covariance matrix and the corresponding sampling covariance matrix. Because metabolites are continuous traits, both sample and population prevalences were set to NA, and we used the LD scores and weights provided by the LDSC developers^2^. Third, we used the sumstats function implemented in genomic SEM to standardize SNP coefficients and standard errors so that they were scaled relative to unit-variance phenotypes, while also ensuring that SNP effects were harmonized across phenotypes with respect to the same reference allele^1^. To calculate SNP variance across traits, we used the 1000 Genomes Phase 3 reference file provided by the genomic SEM developers, and we used the sample size reported in the original metabolomics GWAS study (N = 136,016) as the total sample size^3^. Finally, we combined the outputs from multivariable LDSC and the harmonized GWAS summary statistics to run the multivariate GWAS using the commonfactorGWAS function. This function combines the genetic covariance structure estimated by LDSC with metabolite-specific GWAS summary statistics, expands the covariance matrices to include SNP effects, and fits a common factor model for each SNP. The resulting summary statistics therefore represent SNP associations with the latent genetic factor rather than with individual metabolites.

#### Comparison of FDR-significant associations across PGS categories.

To assess whether the number of FDR-significant phecode associations differed across PGS categories, PGSes were classified as factor-PGSes (n = 16), cluster-PGSes (n = 25), or selected-PGSes (n = 17). The number of associations with FDR-adjusted *p* < 0.05 was calculated for each PGS. Differences among the three categories were tested using a Kruskal–Wallis test, followed by pairwise Dunn tests with Holm correction for multiple comparisons.

#### Supplementary File 1: Within-cluster genetic correlations of the 41 metabolomic clusters. Heatmaps show pairwise genetic correlations (rg) estimated by LD score regression among the metabolites of each cluster identified by hierarchical clustering (Supplementary Table 3). The number of metabolites in each cluster is shown in parentheses.

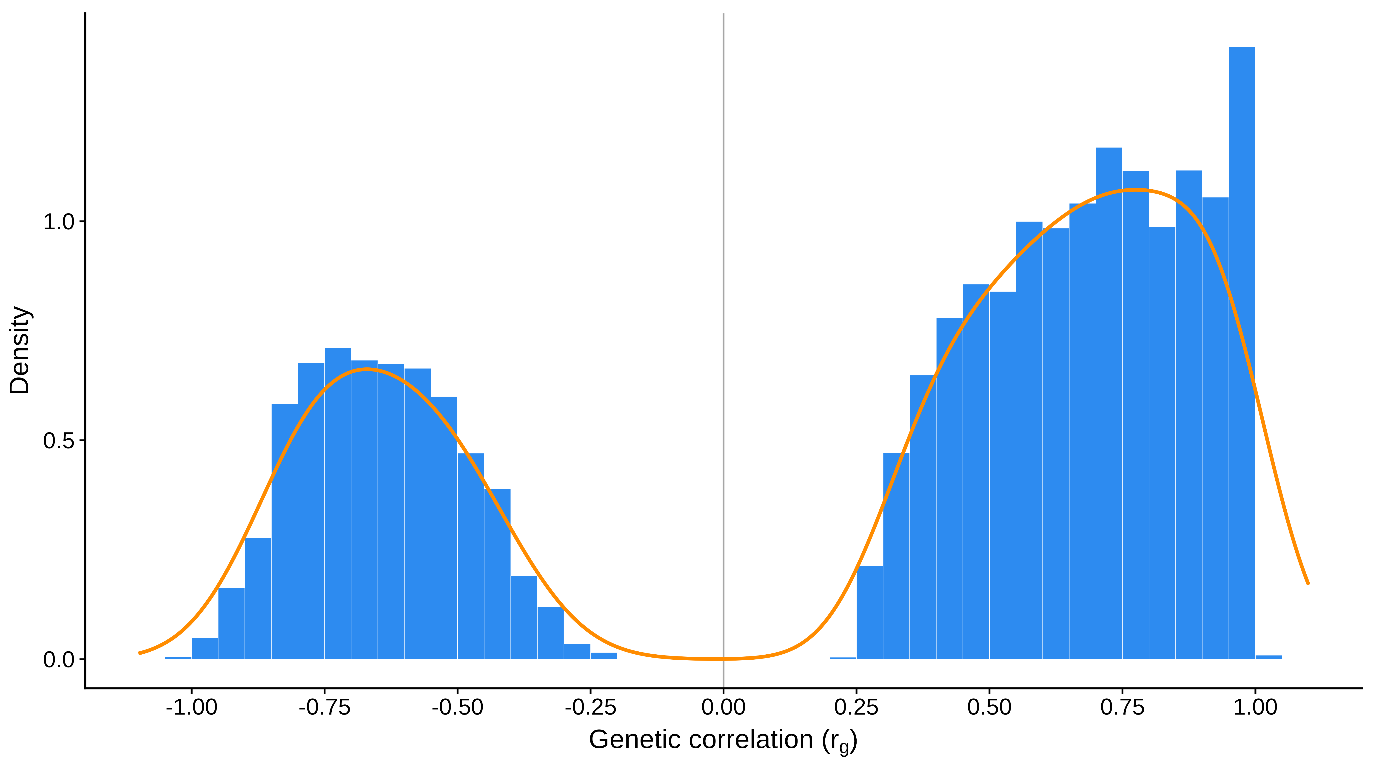

#### Supplementary Figure 1: Distribution of pair-wise genetic correlations between 222 heritable circulating metabolites surviving Bonferroni correction for multiple testing (p<2.04e-6). Full results are available in Supplementary Table 2.

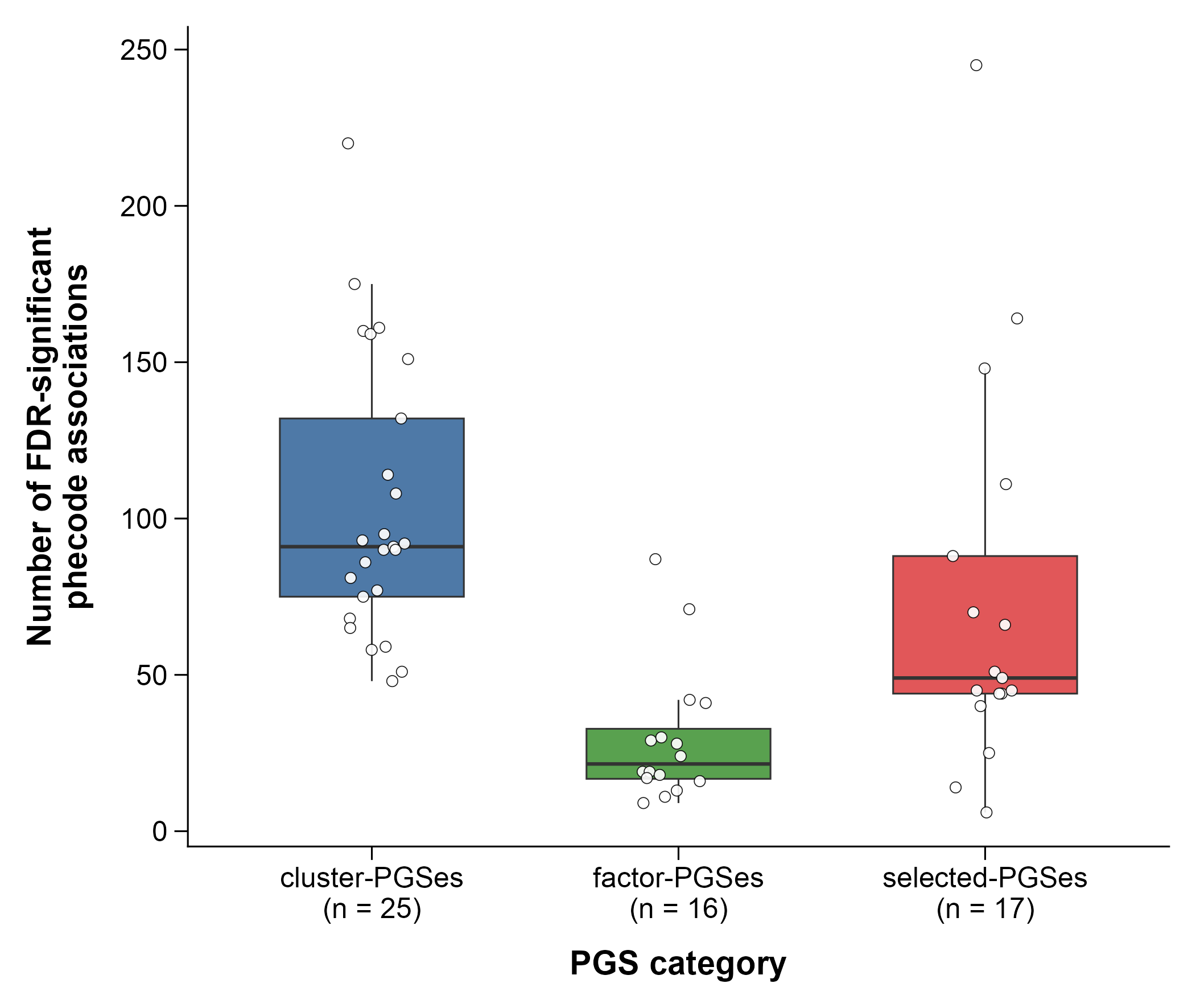

#### Supplementary Figure 2: Number of FDR-significant phecode associations across PGS categories. The boxplots show, for each metabolomic PGS, the number of phecodes associated with it after false discovery rate correction (FDR *q*< 0.05) in the UK Biobank. PGSes are grouped into cluster-PGSes, factor-PGSes and selected-PGSes.

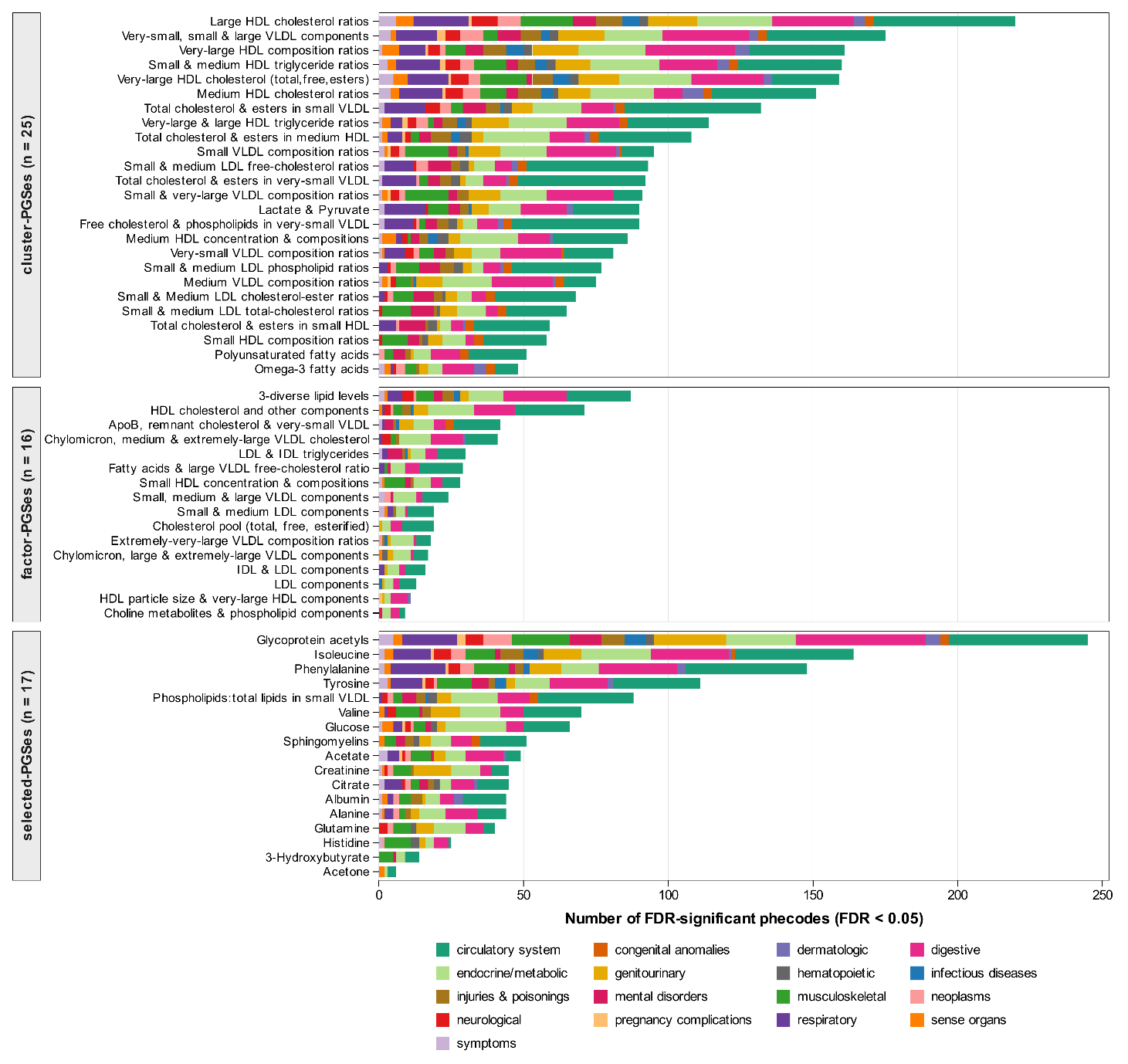

#### Supplementary Figure 3: Number of FDR-significant phecode associations for each metabolomic polygenic score in the UK Biobank. Each horizontal stacked bar shows how many phecodes were associated with each of the 58 metabolomic PGSes after false discovery rate correction (FDR *q* < 0.05). In total, 4,328 significant associations were found across the 639 phecodes tested in 361,855 unrelated UK Biobank participants of European descent. Bar segments are coloured by phecode category. PGSes are grouped by type into cluster-PGSes (*n* = 25), factor-PGSes (*n* = 16) and selected-PGSes (*n* = 17), and within each group they are ordered by their number of significant phecodes. Associations were estimated by logistic regression adjusted for age, sex and the top 10 within-ancestry principal components. Full results are available in Supplementary Table 5. PGS, polygenic score; FDR, false discovery rate.

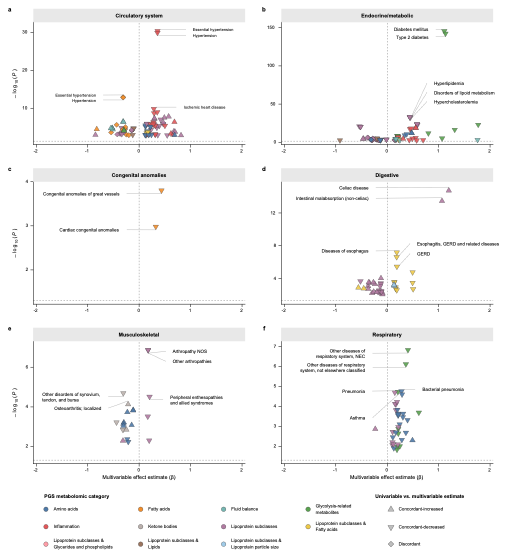

#### Supplementary Figure 4: Independent effects of metabolomic polygenic scores within phecode categories. Volcano plots of multivariable logistic regression analyses in the UK Biobank for the (a) circulatory system, (b) endocrine/metabolic, (c) congenital anomalies, (d) digestive, (e) musculoskeletal, and (f) respiratory phecode categories. Within each category, PGSes enriched for that category were modelled jointly for each phecode, adjusting for age, sex, and the top 10 within-ancestry principal components. Each point represents a PGS–phecode association surviving Bonferroni correction for the number of tests within each phecode category. The x axis shows the multivariable effect estimate (β, log odds ratio), and the y axis shows −log10(P). Points are coloured by the metabolomic category of the PGS. Shapes compare the multivariable estimate with the univariable estimate. Upward triangles (concordant-increased) indicate a multivariable estimate with the same direction as, and a larger magnitude than, the univariable estimate. Downward triangles (concordant-decreased) indicate the same direction and an attenuated magnitude. Diamonds (discordant) indicate opposite effect directions. Labels indicate the phecodes of the five strongest associations within each category. GERD, gastro-oesophageal reflux disease; NEC, not elsewhere classified; NOS, not otherwise specified; PGS, polygenic score.
