## Supplementary File 1 for "Multivariate Genome-wide Modeling Reveals Widespread Pleiotropy Linking Circulating Metabolites to Human Diseases"

### Within-cluster genetic correlations



#### Chylomicron, large & extremely-large VLDL components (n = 16)

| | | | | | | | | | | | | | | | | |
|---|---|---|---|---|---|---|---|---|---|---|---|---|---|---|---|---|
| 1 | | | | | | | | | | | | | | | | |
| 2 | 1.00 | | | | | | | | | | | | | | | |
| 3 | 1.00 | 0.99 | | | | | | | | | | | | | | |
| 4 | 1.00 | 0.99 | 1.00 | | | | | | | | | | | | | |
| 5 | 0.99 | 0.99 | 0.99 | 0.99 | | | | | | | | | | | | |
| 6 | 0.99 | 0.99 | 0.99 | 0.99 | 1.00 | | | | | | | | | | | |
| 7 | 0.99 | 0.99 | 0.99 | 0.99 | 1.00 | 0.99 | | | | | | | | | | |
| 8 | 1.00 | 0.99 | 1.00 | 1.00 | 0.99 | 0.99 | 0.99 | | | | | | | | | |
| 9 | 0.99 | 0.99 | 1.00 | 1.00 | 0.99 | 0.99 | 0.99 | 1.00 | | | | | | | | |
| 10 | 0.99 | 0.99 | 0.99 | 0.99 | 1.00 | 0.99 | 1.00 | 1.00 | 1.00 | | | | | | | |
| 11 | 0.99 | 0.98 | 1.00 | 1.00 | 0.99 | 0.99 | 0.99 | 1.00 | 1.00 | 0.99 | | | | | | |
| 12 | 0.99 | 0.98 | 0.99 | 0.99 | 0.99 | 0.99 | 1.00 | 0.99 | 0.99 | 1.00 | 0.99 | | | | | |
| 13 | 0.99 | 0.99 | 0.98 | 0.98 | 1.00 | 0.99 | 1.00 | 0.99 | 0.99 | 1.00 | 0.98 | 1.00 | | | | |
| 14 | 0.99 | 0.99 | 0.98 | 0.98 | 1.00 | 0.99 | 1.00 | 0.99 | 0.99 | 1.00 | 0.98 | 1.00 | 1.00 | | | |
| 15 | 0.98 | 0.98 | 0.98 | 0.98 | 0.99 | 0.98 | 1.00 | 0.99 | 0.99 | 1.00 | 0.98 | 1.00 | 1.00 | 1.00 | | |
| 16 | 0.99 | 0.99 | 0.98 | 0.98 | 1.00 | 0.99 | 1.00 | 0.99 | 0.99 | 1.00 | 0.99 | 1.00 | 1.00 | 1.00 | 1.00 | |
| | 1 | 2 | 3 | 4 | 5 | 6 | 7 | 8 | 9 | 10 | 11 | 12 | 13 | 14 | 15 | 16 |

1. Total Cholesterol in large VLDL
2. Cholesterol esters in large VLDL
3. Free cholesterol in large VLDL
4. Phospholipids in large VLDL
5. Total cholesterol in very large VLDL
6. Cholesterol esters in very large VLDL
7. Free cholesterol in very large VLDL
8. Total lipids in very large VLDL
9. Concentration of very large VLDL particles
10. Phospholipids in very large VLDL
11. Triglycerides in very large VLDL
12. Free cholesterol levels in chylomicrons and extremely large VLDL
13. Total lipid levels in chylomicrons and extremely large VLDL
14. Concentration of chylomicrons and extremely large VLDL particles
15. Phospholipid levels in chylomicrons and extremely large VLDL
16. Triglyceride levels in chylomicrons and extremely large VLDL

#### IDL & LDL components (n = 7)

| | | | | | | | |
|---|---|---|---|---|---|---|---|
| 1 | | | | | | | |
| 2 | 1.00 | | | | | | |
| 3 | 0.99 | 0.97 | | | | | |
| 4 | 0.99 | 0.99 | 0.97 | | | | |
| 5 | 0.98 | 0.99 | 0.95 | 1.00 | | | |
| 6 | 0.99 | 0.99 | 0.98 | 1.00 | 0.99 | | |
| 7 | 0.99 | 0.97 | 1.00 | 0.97 | 0.96 | 0.98 | |
| | 1 | 2 | 3 | 4 | 5 | 6 | 7 |

1. Total Cholesterol in IDL
2. Cholesterol esters in IDL
3. Free cholesterol in IDL
4. Total lipids in IDL
5. Concentration of IDL particles
6. Phospholipids in IDL
7. Free cholesterol in large LDL

#### Very-small, small & large VLDL components (n = 6)

| | | | | | | |
|---|---|---|---|---|---|---|
| 1 | | | | | | |
| 2 | -0.98 | | | | | |
| 3 | -0.98 | 1.00 | | | | |
| 4 | -0.98 | 0.99 | 1.00 | | | |
| 5 | -0.98 | 1.00 | 1.00 | 0.99 | | |
| 6 | -0.97 | 0.99 | 0.98 | 0.98 | 0.98 | |
| | 1 | 2 | 3 | 4 | 5 | 6 |

1. Free cholesterol to total lipids ratio in large LDL
2. Free cholesterol in small VLDL
3. Total lipids in small VLDL
4. Concentration of small VLDL particles
5. Phospholipids in small VLDL
6. Triglycerides in very small VLDL

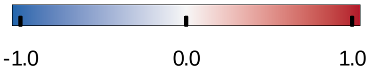

### Within-cluster genetic correlations



#### LDL components (n = 14)

| | | | | | | | | | | | | | | |
|---|---|---|---|---|---|---|---|---|---|---|---|---|---|---|
| 1 | | | | | | | | | | | | | | |
| 2 | 1.00 | | | | | | | | | | | | | |
| 3 | 1.00 | 1.00 | | | | | | | | | | | | |
| 4 | 1.00 | 1.00 | 1.00 | | | | | | | | | | | |
| 5 | 0.99 | 0.99 | 1.00 | 1.00 | | | | | | | | | | |
| 6 | 0.99 | 1.00 | 1.00 | 1.00 | 1.00 | | | | | | | | | |
| 7 | 1.00 | 1.00 | 1.00 | 0.99 | 0.99 | 0.99 | | | | | | | | |
| 8 | 1.00 | 1.00 | 1.00 | 0.99 | 0.99 | 0.99 | 1.00 | | | | | | | |
| 9 | 0.99 | 0.99 | 0.99 | 0.99 | 1.00 | 0.99 | 0.99 | 0.99 | | | | | | |
| 10 | 0.99 | 0.98 | 0.99 | 0.99 | 1.00 | 0.99 | 0.99 | 0.99 | 1.00 | | | | | |
| 11 | 1.00 | 0.99 | 0.99 | 0.99 | 0.98 | 0.99 | 1.00 | 0.99 | 0.99 | 0.98 | | | | |
| 12 | 1.00 | 0.99 | 0.99 | 0.99 | 0.98 | 0.99 | 1.00 | 1.00 | 0.98 | 0.98 | 1.00 | | | |
| 13 | 0.98 | 0.98 | 0.98 | 0.98 | 0.99 | 0.98 | 0.99 | 0.98 | 0.99 | 0.99 | 0.99 | 0.98 | | |
| 14 | 0.98 | 0.97 | 0.98 | 0.98 | 0.99 | 0.98 | 0.98 | 0.98 | 0.99 | 0.99 | 0.98 | 0.97 | 1.00 | |
| | 1 | 2 | 3 | 4 | 5 | 6 | 7 | 8 | 9 | 10 | 11 | 12 | 13 | 14 |

1. Total cholesterol levels in LDL
2. Total cholesterol in large LDL
3. Cholesterol esters in large LDL
4. Total lipids in large LDL
5. Concentration of large LDL particles
6. Phospholipids in large LDL
7. Total cholesterol in medium LDL
8. Cholesterol esters in medium LDL
9. Total lipid levels in medium LDL
10. Concentration of medium LDL particles
11. Total Cholesterol in small LDL
12. Cholesterol esters in small LDL
13. Total lipids in small LDL
14. Concentration of small LDL particles

#### Small, medium & large VLDL components (n = 11)

| | | | | | | | | | | | |
|---|---|---|---|---|---|---|---|---|---|---|---|
| 1 | | | | | | | | | | | |
| 2 | 1.00 | | | | | | | | | | |
| 3 | 1.00 | 1.00 | | | | | | | | | |
| 4 | 0.99 | 0.99 | 0.99 | | | | | | | | |
| 5 | 1.00 | 0.99 | 0.99 | 1.00 | | | | | | | |
| 6 | 1.00 | 1.00 | 0.99 | 1.00 | 1.00 | | | | | | |
| 7 | 0.99 | 0.99 | 0.99 | 1.00 | 1.00 | 1.00 | | | | | |
| 8 | 0.99 | 0.99 | 1.00 | 0.99 | 0.99 | 1.00 | 0.99 | | | | |
| 9 | 0.98 | 0.98 | 0.98 | 1.00 | 0.99 | 0.99 | 0.99 | 0.98 | | | |
| 10 | 0.98 | 0.98 | 0.98 | 0.99 | 0.99 | 0.99 | 0.99 | 0.99 | 0.99 | | |
| 11 | 1.00 | 1.00 | 1.00 | 1.00 | 1.00 | 1.00 | 1.00 | 1.00 | 0.99 | 0.99 | |
| | 1 | 2 | 3 | 4 | 5 | 6 | 7 | 8 | 9 | 10 | 11 |

1. Total lipids in large VLDL
2. Concentration of large VLDL particles
3. Triglycerides in large VLDL
4. Free cholesterol in medium VLDL
5. Total lipids in medium VLDL
6. Concentration of medium VLDL particles
7. Phospholipids in medium VLDL
8. Triglycerides in medium VLDL
9. Serum total triglyceride levels
10. Triglycerides in small VLDL
11. Triglyceride levels in VLDL

#### HDL cholesterol and other components (n = 8)

| | | | | | | | | |
|---|---|---|---|---|---|---|---|---|
| 1 | | | | | | | | |
| 2 | 1.00 | | | | | | | |
| 3 | 0.97 | 0.96 | | | | | | |
| 4 | 0.97 | 0.96 | 1.00 | | | | | |
| 5 | 0.97 | 0.96 | 1.00 | 1.00 | | | | |
| 6 | 0.98 | 0.97 | 1.00 | 1.00 | 0.99 | | | |
| 7 | 0.98 | 0.97 | 1.00 | 1.00 | 0.99 | 1.00 | | |
| 8 | 0.98 | 0.98 | 0.99 | 0.99 | 0.99 | 1.00 | 1.00 | |
| | 1 | 2 | 3 | 4 | 5 | 6 | 7 | 8 |

1. Total cholesterol in HDL2
2. Total cholesterol levels in HDL
3. Total cholesterol in large HDL
4. Cholesterol esters in large HDL
5. Free cholesterol in large HDL
6. Total lipids in large HDL
7. Concentration of large HDL particles
8. Phospholipids in large HDL

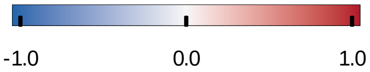

### Within-cluster genetic correlations



#### Chylomicron, medium & extremely-large VLDL cholesterol (n = 5)

| | | | | | |
|---|---|---|---|---|---|
| 1 | | | | | |
| 2 | 0.99 | | | | |
| 3 | 0.98 | 0.99 | | | |
| 4 | 0.98 | 0.98 | 0.96 | | |
| 5 | 0.97 | 0.98 | 0.97 | 0.99 | |
| | 1 | 2 | 3 | 4 | 5 |

1. Total cholesterol in medium VLDL
2. Cholesterol esters in medium VLDL
3. Total cholesterol levels in VLDL
4. Total cholesterol levels in chylomicrons and extremely large VLDL
5. Cholesteryl ester levels in chylomicrons and extremely large VLDL

#### HDL particle size & very-large HDL components (n = 4)

| | | | | |
|---|---|---|---|---|
| 1 | | | | |
| 2 | 0.98 | | | |
| 3 | 0.98 | 1.00 | | |
| 4 | 1.00 | 0.99 | 0.99 | |
| | 1 | 2 | 3 | 4 |

1. Mean diameter of HDL particles
2. Total lipids in very large HDL
3. Concentration of very large HDL particles
4. Phospholipids in very large HDL

#### Medium HDL concentration & compositions (n = 4)

| | | | | |
|---|---|---|---|---|
| 1 | | | | |
| 2 | 0.99 | | | |
| 3 | 0.98 | 1.00 | | |
| 4 | 0.98 | 0.99 | 1.00 | |
| | 1 | 2 | 3 | 4 |

1. Free cholesterol in medium HDL
2. Total lipids in medium HDL
3. Concentration of medium HDL particles
4. Phospholipids in medium HDL

#### Fatty acids & large VLDL free-cholesterol ratio (n = 3)

| | | | |
|---|---|---|---|
| 1 | | | |
| 2 | 0.99 | | |
| 3 | 0.99 | 0.99 | |
| | 1 | 2 | 3 |

1. Free cholesterol to total lipids ratio in large VLDL
2. Saturated fatty acids
3. Total fatty acids

#### Large HDL cholesterol ratios (n = 2)

| | | |
|---|---|---|
| 1 | | |
| 2 | 0.98 | |
| | 1 | 2 |

1. Total cholesterol to total lipids ratio in large HDL
2. Cholesteryl esters to total lipids ratio in large HDL

#### ApoB, remnant cholesterol & very-small VLDL (n = 4)

| | | | | |
|---|---|---|---|---|
| 1 | | | | |
| 2 | 0.99 | | | |
| 3 | 0.98 | 0.98 | | |
| 4 | 0.99 | 0.99 | 1.00 | |
| | 1 | 2 | 3 | 4 |

1. Apolipoprotein B levels
2. Remnant cholesterol (non-HDL, non-LDL -cholesterol)
3. Total lipids in very small VLDL
4. Concentration of very small VLDL particles

#### Extremely-very-large VLDL composition ratios (n = 3)

| | | | |
|---|---|---|---|
| 1 | | | |
| 2 | 0.97 | | |
| 3 | -1.00 | -1.00 | |
| | 1 | 2 | 3 |

1. Total cholesterol to total lipids ratio in very large VLDL
2. Cholesteryl esters to total lipids ratio in very large VLDL
3. Free cholesterol to total lipids ratio in chylomicrons and extremely large VLDL

#### LDL & IDL triglycerides (n = 4)

| | | | | |
|---|---|---|---|---|
| 1 | | | | |
| 2 | 0.98 | | | |
| 3 | 0.98 | 1.00 | | |
| 4 | 0.97 | 1.00 | 0.99 | |
| | 1 | 2 | 3 | 4 |

1. Triglycerides in IDL
2. Triglyceride levels in LDL
3. Triglycerides in large LDL
4. Triglycerides in medium LDL

#### 3-diverse lipid levels (n = 3)

| | | | |
|---|---|---|---|
| 1 | | | |
| 2 | 0.98 | | |
| 3 | 0.96 | 0.99 | |
| | 1 | 2 | 3 |

1. Monounsaturated fatty acids (16:1, 18:1) levels
2. Free cholesterol to total lipids ratio in medium VLDL
3. Triglycerides in small LDL

#### Choline metabolites & phospholipid components (n = 3)

| | | | |
|---|---|---|---|
| 1 | | | |
| 2 | 0.99 | | |
| 3 | 0.99 | 0.98 | |
| | 1 | 2 | 3 |

1. Phosphatidylcholine and other choline levels
2. Total cholines levels
3. Total phosphoglycerides levels

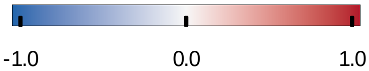

### Within-cluster genetic correlations



#### Cholesterol pool (total, free, esterified) (n = 3)

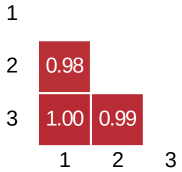


1. Esterified cholesterol levels
2. Free cholesterol levels
3. Serum total cholesterol levels

#### Small & medium LDL components (n = 3)

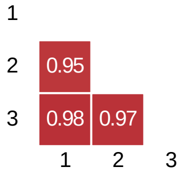


1. Phospholipids in medium LDL
2. Free cholesterol in small LDL
3. Phospholipids in small LDL

#### Small HDL concentration & compositions (n = 3)

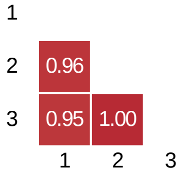


1. Free cholesterol in small HDL
2. Total lipids in small HDL
3. Concentration of small HDL particles

#### Very-large HDL cholesterol (total,free,esters) (n = 3)

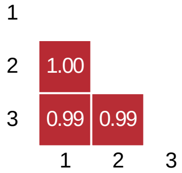


1. Total cholesterol levels in very large HDL
2. Cholesterol esters in very large HDL
3. Free cholesterol in very large HDL

#### Very-large & large HDL triglyceride ratios (n = 2)

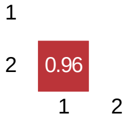


1. Triglycerides to total lipids ratio in large HDL
2. Triglycerides to total lipids ratio in very large HDL

#### Medium HDL cholesterol ratios (n = 2)

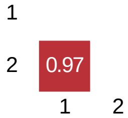


1. Total cholesterol to total lipids ratio in medium HDL
2. Cholesteryl esters to total lipids ratio in medium HDL

#### Small & medium HDL triglyceride ratios (n = 2)

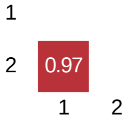


1. Triglycerides to total lipids ratio in medium HDL
2. Triglycerides to total lipids ratio in small HDL

#### Small & medium LDL total-cholesterol ratios (n = 2)

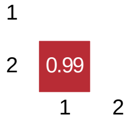


1. Total cholesterol to total lipids ratio in medium LDL
2. Total cholesterol to total lipids ratio in small LDL

#### Small & Medium LDL cholesterol-ester ratios (n = 2)

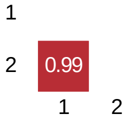


1. Cholesteryl esters to total lipids ratio in medium LDL
2. Cholesteryl esters to total lipids ratio in small LDL

#### Small & medium LDL free-cholesterol ratios (n = 2)

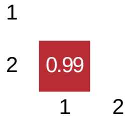


1. Free cholesterol to total lipids ratio in medium LDL
2. Free cholesterol to total lipids ratio in small LDL

#### Small & medium LDL phospholipid ratios (n = 2)

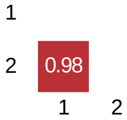


1. Phospholipids to total lipids ratio in medium LDL
2. Phospholipids to total lipids ratio in small LDL

#### Medium VLDL composition ratios (n = 2)

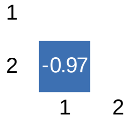


1. Total cholesterol to total lipids ratio in medium VLDL
2. Triglycerides to total lipids ratio in medium VLDL

#### Omega-3 fatty acids (n = 2)

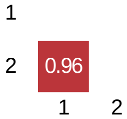


1. Docosahexaenoic acid (22:6) levels
2. Omega-3 fatty acids levels

#### Polyunsaturated fatty acids (n = 2)

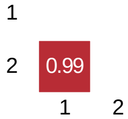


1. Omega-6 fatty acids levels
2. Polyunsaturated fatty acids

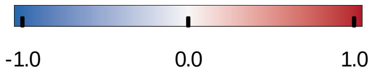

### Within-cluster genetic correlations



#### Small HDL composition ratios (n = 2)

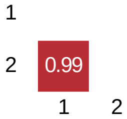


1. Total cholesterol to total lipids ratio in small HDL
2. Cholesteryl esters to total lipids ratio in small HDL

#### Small & very-large VLDL composition ratios (n = 2)

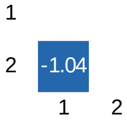


1. Cholesteryl esters to total lipids ratio in small VLDL
2. Triglycerides to total lipids ratio in very large VLDL

#### Very-small VLDL composition ratios (n = 2)

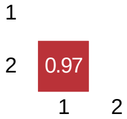


1. Total cholesterol to total lipids ratio in very small VLDL
2. Cholesteryl esters to total lipids ratio in very small VLDL

#### Total cholesterol & esters in medium HDL (n = 2)

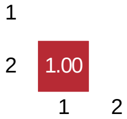


1. Total cholesterol levels in medium HDL
2. Cholesterol esters in medium HDL

#### Total cholesterol & esters in small VLDL (n = 2)

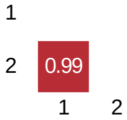


1. Total cholesterol in small VLDL
2. Cholesterol esters in small VLDL

#### Small VLDL composition ratios (n = 2)

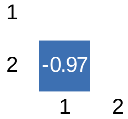


1. Total cholesterol to total lipids ratio in small VLDL
2. Triglycerides to total lipids ratio in small VLDL

#### Very-large HDL composition ratios (n = 2)

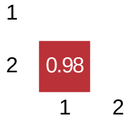


1. Total cholesterol to total lipids ratio in very large HDL
2. Cholesteryl esters to total lipids ratio in very large HDL

#### Free cholesterol & phospholipids in very-small VLDL (n = 2)

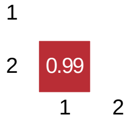


1. Free cholesterol in very small VLDL
2. Phospholipids in very small VLDL

#### Lactate & Pyruvate (n = 2)

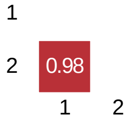


1. Lactate levels
2. Pyruvate levels

#### Total cholesterol & esters in small HDL (n = 2)

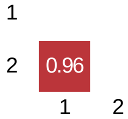


1. Total cholesterol levels in small HDL
2. Cholesterol esters in small HDL

#### Total cholesterol & esters in very-small VLDL (n = 2)

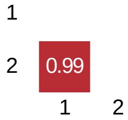


1. Total cholesterol in very small VLDL
2. Cholesterol esters in very small VLDL

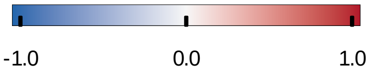
